# A reusable workflow for preprocessing PPMI clinical data and its impact on prediction and longitudinal analysis

**DOI:** 10.64898/2026.12.26.26371495

**Authors:** Jing Wang, Pengwei Wang, Yanfang Chen, Kunpeng Xia

## Abstract

**Objective:** To determine how the choice of clinical records, predictor coding and visit dates affects estimates from the Parkinson’s Precision Medicine Initiative (PPMI).

**Methods:** We compared direct extraction from curated tables with a workflow that verified forms and dates and revised coding and imputation. We reserved 30% of participants for testing. We evaluated each workflow in its own sample, then matched training participants, test participants and outcomes. We compared treatment documentation in a common risk set and autonomic symptoms at matched visits.

**Results:** Motor mean absolute error was 3.487 versus 3.467 points in 284 matched test participants (difference *−*0.020, 95% interval *−*0.050 to +0.003). The cognitive Brier score fell from 0.0928 to 0.0866 in the respective test samples but changed from 0.0868 to 0.0870 in 180 matched participants. Among 1,056 participants, the estimated probability of first treatment documentation by month 24 was 76.17% by scheduled visit and 64.18% by form month (difference *−*11.99 percentage points, 95% interval *−*14.13 to *−*9.95). The difference narrowed to +0.36 percentage points by month 27. Across 6,401 matched visits in 2,096 prodromal participants, autonomic scores rose by 0.247 versus 0.236 points per year.

**Conclusions:** Both prediction errors changed little after matching. The apparent gain in cognitive prediction depended on eligibility. Visit timing most clearly affected treatment documentation at the two-year boundary.

## 1 Introduction

A participant attends a second-year visit 25 months after baseline. Treatment is recorded for the first time at that visit. An analysis of treatment by the scheduled second-year visit counts the record. An analysis ending exactly 24 months after baseline does not. Both analysts can extract the same value from the same dataset. The first estimate describes documentation by a planned visit. The second describes documentation within a fixed period.

The Parkinson’s Precision Medicine Initiative (PPMI) collects repeated clinical measurements in people with Parkinson’s disease (PD) and in people enrolled before a clinical diagnosis [1, 2]. Its curated tables bring measurements from several sources together on one row per visit. In a replication study, Germani and colleagues identified all 82 participants in the original PPMI analysis. For four of them, the visit selected as baseline differed from the one used in the original analysis [3]. Even within a visit, the clinical assessment, completion of a questionnaire and availability of a result can fall in different months. A score that describes the baseline period may have been obtained too late for a prediction made at its start.

Health data quality frameworks distinguish conformity to expected formats, completeness and plausibility [4–7]. A flagged value still requires a decision about its use [8]. For example, a body mass index (BMI) can agree with recorded height and weight even when a source measurement has the wrong unit or magnitude [9, 10]. For PPMI, the Parkinson’s Insight Engine Data Cleaner (PIE-clean) provides tools to load, merge and preprocess tables [11]. Once the tables have been assembled, the investigator must decide whether each field represents the intended measurement at the time required by the study.

Differences in predictor measurement can change discrimination and calibration [12–14]. Quantitative error analyses examine the consequences of assumed measurement errors [15]. In primary care records, van Os and colleagues found that both the definition of a cardiovascular event and the handling of incomplete records affected risk calibration [16]. Missing predictors also pose a problem when applying a model to a new patient [17]. In a longitudinal cohort, checking a date may remove a predictor, change the target visit or exclude a participant entirely. A reduction in average error could therefore reflect the people retained for evaluation. Conversely, individual predictions can change even when average error remains similar [18].

We examined four questions that depend on different parts of the clinical record. Studies of PD have used motor scores to describe progression and predict future function [19, 20]. Baseline clinical and biomarker measurements have also been used to predict cognitive status at two years [21]. In a PPMI study of time to the first impaired cognitive rating, Negida restricted clinical predictors to measurements taken at the initial cognitive assessment or in the preceding three months [22]. The start of symptomatic treatment is a separate milestone that requires a time origin and a definition of the event [23]. Longitudinal studies of autonomic symptoms draw on repeated responses across several domains [24].

We developed a workflow that links the handling of each clinical field to its role in the analysis. We asked how estimates changed when each procedure determined its own sample and how much of the difference remained when both procedures used the same people. For prediction we also fixed the training and test assignments, target visits and observed outcomes. For treatment we compared the timing of the first positive annual record in the same participants. For symptom trajectories we fixed the visits and varied the scoring rules and elapsed times.

## 2 Methods

### 2.1 Data sources and design

We conducted a retrospective methods study using the 10 August 2026 curated release retrieved on 22 October 2026. Supplementary Table S1 gives the export and acquisition dates for the clinical forms. We used cohort membership at enrolment. Both workflows required a baseline visit by July 2026 and retained scheduled annual visits through that month according to the curated clinical visit date. The full workflow also applied the July cutoff to the linked outcome forms. We excluded premature withdrawal and special symptomatic therapy visits from both workflows. This restriction gave both time scales the same schedule of visits for detecting treatment.

We linked source forms by participant and visit within the released panel. The source exports allowed us to check measurement dates, examine item responses and compare fields describing the same assessment. We did not add participants or annual visits found only in later exports. The later files may incorporate corrections made after the curated release. The analysis therefore reconstructs measurement history with information available at review. It cannot show when a clinician could retrieve an entry from the database.

We examined field availability and individual measurement errors before defining the four comparisons. The analyses were retrospective and were not preregistered. We drew on guidance for reporting prediction studies and assessing bias [25, 26] to describe eligibility, missing data and evaluation. Supplementary Table S2 lists the field definitions and decisions.

### 2.2 A workflow for clinical tables

We distinguished three decisions (Figure 1). First, do the source records support the value? Second, does the observation meet the requirements of the study question? Third, how will the analysis use the retained data? For example, an accurately scored questionnaire completed after the prediction deadline cannot supply a baseline predictor. The model must then handle a missing input. A missing outcome at the target visit can instead determine whether the person contributes to evaluation.

**Figure 1.**
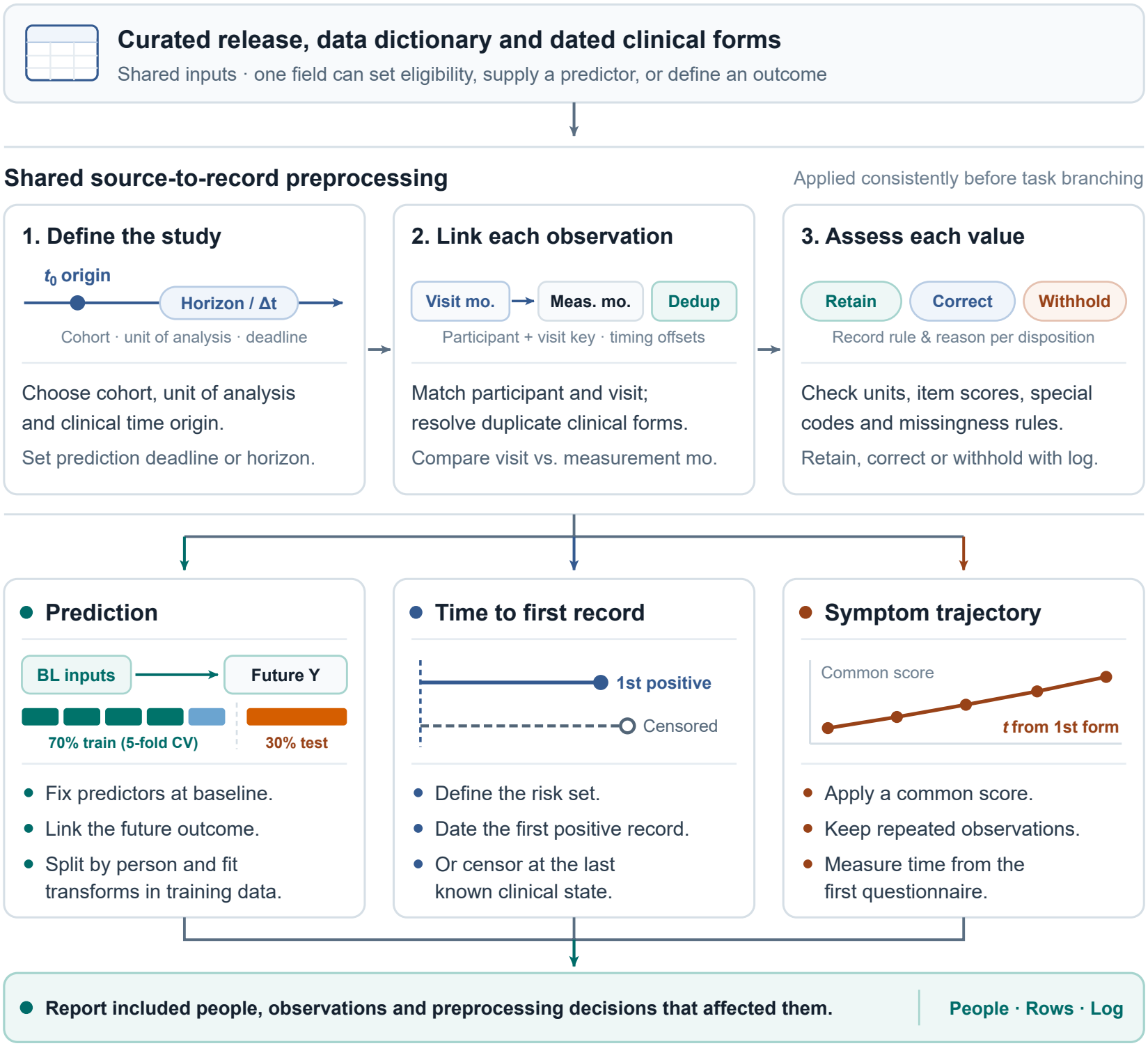
From a released visit row to an analysis record. The same field can determine eligibility, supply a predictor or define an outcome. The three branches show which records and dates to retain for each use. Comparing two extraction procedures is an evaluation of the workflow, separate from applying it in a study.

Direct extraction used values curated by PPMI, scheduled visits and the transformations needed to fit the models. Both prediction approaches shared a deadline for using baseline information. The full workflow additionally checked the source of each dynamic measurement, how it was scored and how long before baseline it was obtained. Both autonomic analyses used the same source questionnaires because the study score required a subset of items. Table 1 summarises these decisions. Supplementary Tables S7–S10 provide reporting examples and Tables S11–S16 describe adaptations to other study designs.

**Table 1.** Decisions when building an analysis from PPMI clinical tables.

| **Decision** | **Direct approach** | **Full workflow** |
|---|---|---|
| Record selection | Use the released visit row. | Match participant and event. Resolve duplicates at the level of the required score, state and month. |
| Time origin | Apply the shared prediction dead-line. Use the scheduled follow-up year. | Check measurement windows and calculate elapsed months for the selected observation. |
| Meaning of values | Retain released codes and totals. | Check units, item ranges, reverse scoring, special responses, education adjustment and derived values. |
| Eligibility | Use available scores or indicators at designated visits. | Separate invalid, unavailable and uncertain entries. Rebuild eligibility, target visits and last observations. |
| Predictor coding | Use numeric codes and training medians. | Use training modes for categorical variables and me-dians for continuous variables. Encode handedness relative to right-handedness. |
| Analysis records | Retain the records selected by visit label and available values. | Record why each measurement was used or withheld and how this affected predictors, outcomes and follow-up. |

**Note.** Both approaches used the same baseline month for a given participant and withheld information known to arrive later. The symptom analyses used the same set of questionnaire items. Participant identifiers served only for linkage and splitting. PPMI denotes the Parkinson’s Precision Medicine Initiative.

#### 2.2.1 Data releases and record linkage

We used the curated release to define the participants and visits, then looked for the relevant form for each participant and event. The dictionary for that release identified the source fields and scoring rules [2]. The observation unit determines which keys are sufficient. For example, one visit can contain more than one motor examination. For comparisons across releases, determine eligibility and follow-up separately within each release. Use the archived extract to establish what was recorded at each release and document later corrections separately.

#### 2.2.2 Time origins and information availability

The intended prediction time was the end of the formal baseline assessment. We had visit start dates for some participants but lacked independent confirmation of the last baseline assessment. We therefore used the clinical baseline month as a proxy. If that month preceded enrolment or the documented start of the same visit, we could not establish a credible origin and excluded the participant from both prediction tasks. We never extended the window to the last available predictor. Treatment follow-up retained its own origin at the clinical baseline visit.

We treated observations within a month as contemporaneous. Both approaches withheld predictors known to have been collected later, even if the curated row carried the baseline label. We used measurement month as a proxy for availability. A result returned later can still be unavailable at the intended decision time [27]. The full workflow required baseline forms in the same month or up to three months earlier, with a separate screening rule for cognition.

#### 2.2.3 Variable definitions and clinical scoring

We checked item responses against the scoring rules for the relevant release. For instance, we verified the state subscale of the State-Trait Anxiety Inventory [28]. When no authorised substitution applied, we required complete, valid items. For the Montreal Cognitive Assessment (MoCA), we preferred an eligible baseline form. If it was absent, outside the window or unscorable, we allowed a screening form from the same enrolment period up to six months earlier. We applied the education adjustment once. When the release used screening and an eligible baseline form carried a different score, we selected the baseline measurement. Both measurements could be valid. We never supplied a missing released score from another form. The cognitive outcome was a separate investigator rating, distinct from a screening threshold or a full clinical diagnosis [29].

#### 2.2.4 Unusual values and duplicate records

We retained unusual values supported by the source record. We withheld a confirmed error when the source could not establish the correct value. A percentile alone did not determine removal. For repeated forms we checked agreement at the level required by the task. A consistent treatment state could supply a baseline predictor even when several dates were recorded, in which case we used the most recent eligible entry. Dating first documentation required a unique month. Likewise, equal questionnaire totals can conceal different responses, so analyses of individual symptoms require agreement on the relevant items.

#### 2.2.5 Missing measurements and longitudinal histories

We distinguished a missing visit from a missing field at an observed visit. An unavailable predictor left the remaining measurements intact. A missing outcome could instead remove the record from evaluation. For repeated predictions, each history should end at the corresponding decision time. The number of observations and the time since the last measurement describe how much evidence supports a historical summary. Both prediction tasks here used only baseline predictors.

#### 2.2.6 Outcome ascertainment and eligibility

We defined which evidence could establish an outcome before selecting a follow-up record. For a composite event, a single positive component may settle the question even when other components are missing. For an event first documented during follow-up, eligibility depends on what was known at entry. If a later visit or test establishes eligibility, the analysis must account for when the person entered the risk set [30]. The four tasks below illustrate how these decisions affect the records available for analysis.

### 2.3 Two-year prediction tasks

We used the motor experiences of daily living score from Part II of the Movement Disorder Society-sponsored revision of the Unified Parkinson’s Disease Rating Scale (MDS-UPDRS II). This score ranges from 0 to 52, with higher values indicating greater difficulty [31]. The cognitive task required a normal investigator rating at baseline. For source verification we used the routine Cognitive Categorization page (COGCATG) at baseline and follow-up. The outcome was an investigator rating of mild cognitive impairment or dementia at the selected visit. We accepted codes 1 (normal), 2 (mild cognitive impairment) and 3 (dementia). Unknown status supplied no outcome. A single qualifying rating sufficed.

Direct extraction used the observed outcome at the scheduled second-year visit (V06). The full workflow required the released outcome to agree with a source form dated 21–27 months after baseline and no later than July 2026. If a participant had multiple eligible visits in the same month, we excluded all visits in that month. We then chose the remaining assessment closest to month 24, preferring the earlier month in a tie. Participants could contribute an observed outcome even if their follow-up window had yet to close.

Both tasks used the same 13 clinical concepts. They were age, years since diagnosis, years since first symptoms, sex, education, handedness, BMI, depression, daytime sleepiness, state anxiety, treatment status, MoCA and MDS-UPDRS II. Direct extraction used age and time since diagnosis at enrolment. The full workflow calculated intervals using age at the baseline visit and checked apparent reversals of onset and diagnosis against the original months. We distinguished the treatment question on the examination form from the levodopa equivalent daily dose. The historical medication form included a category for other drugs. The newer examination form specifies levodopa formulations, dopamine agonists and deep brain stimulation [32, 33]. We retained a source-confirmed negative response when the only discrepancy was a positive dose.

We randomly reserved 30% of baseline participants with PD for testing and retained 70% for development. Each person kept the same assignment across tasks and preprocessing stages. We estimated prediction error within the development set by five-fold cross-validation [34]. At each iteration we started from the unimputed data, estimated the transformations on four folds, fitted the model and predicted the fifth fold [35]. We then refitted each procedure on its full development sample and applied it to the corresponding test sample. Only training observations contributed to the imputation values, scaling parameters and regression coefficients.

Direct extraction used training medians and the numeric handedness code. The full workflow used training modes for sex, treatment and handedness and medians for continuous predictors. Two binary columns encoded left and mixed handedness relative to right-handedness, yielding 14 inputs. We centred and scaled all inputs using training statistics. Across stages we used the same scikit-learn estimators [36]. Ridge regression with penalty 10 predicted motor scores, restricted to 0–52 [37]. Logistic regression with inverse regularisation strength 0.1 predicted cognitive status.

### 2.4 First documented treatment

Participants with PD needed a negative baseline treatment record and at least one subsequent annual assessment with known status. Direct extraction used the released baseline indicator. The full workflow also required a matching negative indicator on a baseline form dated in the baseline month or the preceding three months. Follow-up began in the baseline clinical visit month in both workflows. We defined the event as the first positive annual record of dopaminergic treatment or deep brain stimulation. In the absence of a positive record, follow-up ended at the last observed status. A missed visit provided no evidence about treatment. We estimated the cumulative probability of first documentation as one minus the Kaplan–Meier survival estimate. We evaluated it at month 24 and at the upper edge of the two-year prediction window, month 27.

We assigned scheduled months in the direct approach. We next replaced scheduled times with elapsed clinical visit months, keeping the released status. Finally, we checked the indicator against the motor examination form and used the form month (INFODT) for follow-up records. The separate examination date (EXAMDT) pertains to motor testing [38]. Conflicting states or months for the same event did not supply a verified record. For each time scale we combined known states at the same month only when they agreed. For the primary event analysis we retained the meaning of the treatment indicator as recorded on the form. We separately withheld negative indicators accompanied by a positive recorded dose to assess how much that ambiguity mattered. These analyses concern when an annual record documents treatment. Actual initiation could occur between assessments [39].

### 2.5 Autonomic symptom trajectories

For the prodromal cohort we linked questionnaires to baseline and the first three scheduled annual visits. We summed the first 21 items of the Scales for Outcomes in Parkinson’s Disease–Autonomic Dysfunction questionnaire (SCOPA-AUT) to measure nonsexual symptoms (maximum 63). Direct extraction used the clinical visit cutoff alone. It summed responses of 0–3 without rescaling when at least 18 items were available and treated 9 as missing. The full workflow assigned 3 points to a response of 9 on these items under the release dictionary and required all 21 scores. It also required the questionnaire to fall within three months of the clinical visit and no later than July 2026. The omitted sexual-function items have a different rule for 9.

We required a baseline and at least one later observation. The direct estimate used planned visits at zero, one, two and three years. The full estimate used elapsed time from the baseline questionnaire. We fitted a common linear slope with a separate intercept for each participant by subtracting each person’s mean time and mean score before regression. This estimate gives more weight to participants with more variation in observation times. It describes change within participants over the observed period. We changed special-response coding and then completion requirements. The final step applied both the timing checks and the observed time scale.

### 2.6 Paired comparisons and uncertainty

We first allowed each workflow to determine its own development and evaluation samples. We then matched participants separately within the training and test sets, requiring identical target visits and observed outcomes, and refitted both procedures in the common training sample. We compared mean absolute error (MAE) for motor scores and the Brier score for cognitive status. Lower values indicate smaller errors. We also summarised absolute changes in each person’s prediction and calculated the area under the receiver operating characteristic curve (AUC) for cognition.

We compared four successive stages on the matched samples. The first used direct extraction. The second withheld only confirmed BMI errors in addition to the common time restrictions. The third applied all source, history and timing checks while retaining numeric coding and median imputation. The fourth used type-specific imputation and encoded handedness as an unordered category. Differences between successive stages depend on their order.

For treatment we paired participants with eligible follow-up under both workflows, allowing the event and time to change. For autonomic symptoms we matched individual visits before re-estimating the slopes. We calculated paired differences as full minus direct before rounding. For each task we drew 2,000 bootstrap samples of participants, keeping each person’s observations together across workflows. We recalculated the cumulative probabilities and slopes in each sample. For prediction we resampled paired test losses with the fitted models held fixed. We used the 2.5th and 97.5th percentiles of each set of differences to form pointwise 95% intervals.

## 3 Results

### 3.1 Who entered each analysis

The July cutoff retained 1,681 of 1,684 baseline PD records and 2,930 of 2,935 prodromal records. The clinical baseline month preceded enrolment for 206 people and the recorded visit start for 44, with 42 in both groups. This left 1,473 people with a usable proxy for the prediction origin. Of these, 988 had a normal baseline cognitive rating under both definitions. The common motor and cognitive samples comprised 983 and 633 people, respectively (Table 2). In both tasks everyone eligible under both approaches contributed the same target visit and outcome. The common samples included 284 and 180 test participants, respectively.

**Table 2.** Participant overlap between direct extraction and full preprocessing.

| **Analysis** | **Direct** | **Full** | **Direct only** | **Full only** | **Both** | **Paired** |
|---|---|---|---|---|---|---|
| Motor score | 1,044 | 984 | 61 | 1 | 983 | 983 |
| Cognitive status | 671 | 634 | 38 | 1 | 633 | 633 |
| Treatment | 1,122 | 1,056 | 66 | 0 | 1,056 | 1,056 |
| Autonomic symptoms | 2,128 | 2,103 | 32 | 7 | 2,096 | 2,096 |

**Note.** The first two rows include both development and test participants. Supplementary Table S4 separates them. Both denotes eligibility for both workflows. Pairing also required the same visit and value for prediction and the same visits for symptom trajectories. Participants could contribute to more than one task.

Of 19,149 predictor entries for 1,473 participants, 104 were missing in the release. Both workflows withheld 51 values measured after the prediction month. The full workflow withheld another 29, bringing the number of withheld values to 80. Timing accounted for 65 of the 80, quality or unresolved discrepancies for nine and insufficient source information for six (Figure 2). Among 1,455 usable MoCA scores, 382 came from baseline and 1,073 from screening. Forty screening measurements preceded baseline by four to six months. In 24 participants the selected baseline score differed from the screening score in the release.

**Figure 2.**
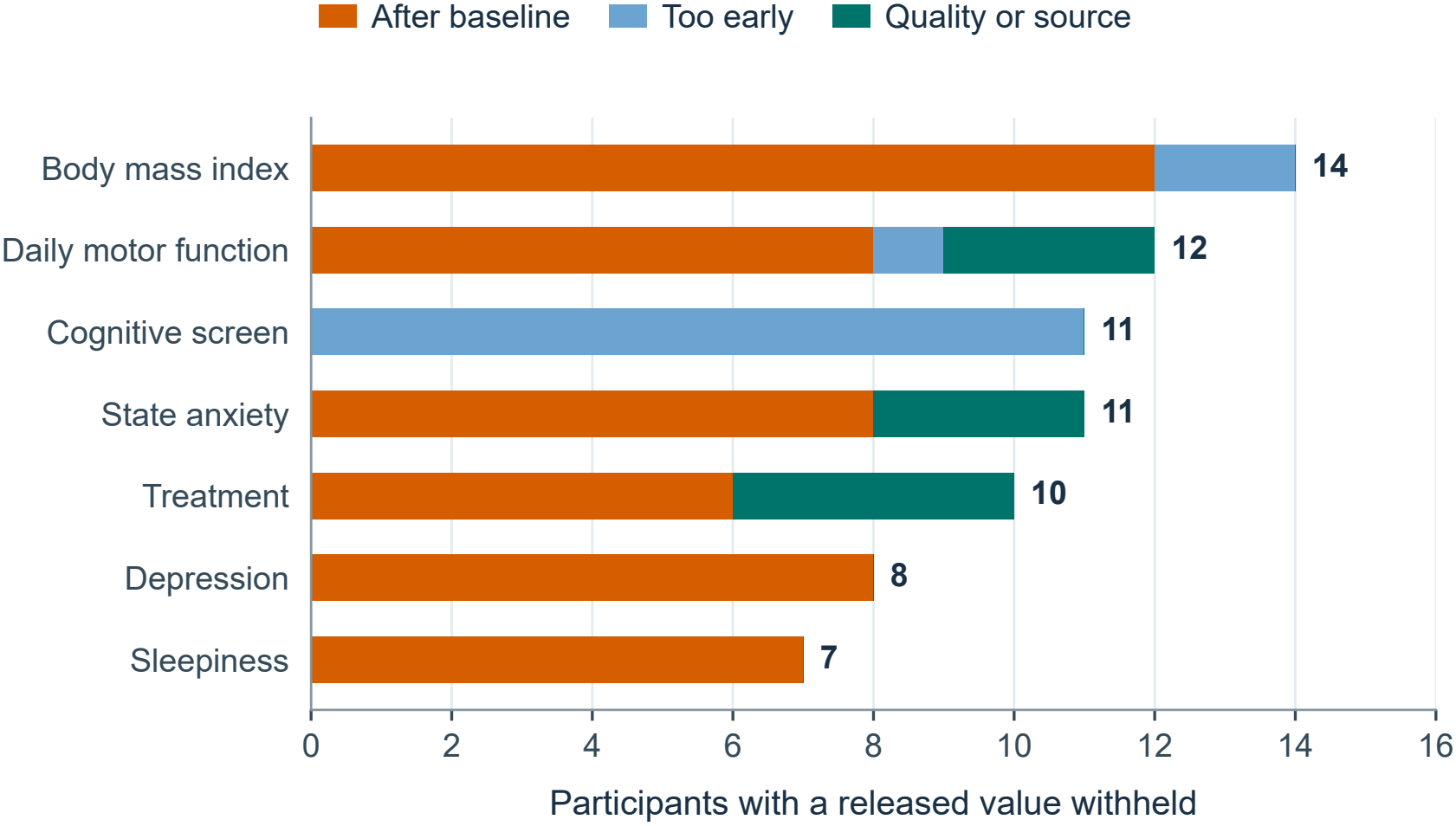
Reasons for withholding released predictor values. The seven predictors shown account for 73 of the 80 withheld entries among 1,473 participants. The other seven involved time since diagnosis or symptom onset. We counted one primary reason per entry. A participant could contribute to several bars. Quality or source includes incomplete responses, score discrepancies and absent source dates.

Before imputation, 155 predictor entries were unavailable under direct extraction and 184 under the full workflow. Among the 983 matched motor participants, the corresponding counts were 67 and 78. Among the 633 matched cognitive participants, they were 32 and 44. Values or availability changed for 275 and 217 participants, respectively. Age at the baseline visit differed from enrolment age for 264 and 206, respectively (Supplementary Table S3).

### 3.2 Prediction performance and individual changes

Motor MAE was 3.482 points in 302 test participants under direct extraction and 3.470 in 285 under the full workflow. In the matched test sample the difference was *−*0.020 points (95% interval *−*0.050 to +0.003). For cognition, 19 of 192 test participants had an impaired rating under direct extraction and 16 of 181 under the full workflow. The Brier score fell from 0.0928 to 0.0866 in these different samples. Among the 180 matched test participants, the difference was +0.0002 (95% interval *−*0.0014 to +0.0018). AUC was 0.619 for direct extraction and 0.595 for the full workflow (Tables 3 and 4). Supplementary Table S4 gives development and test results separately.

**Table 3.**
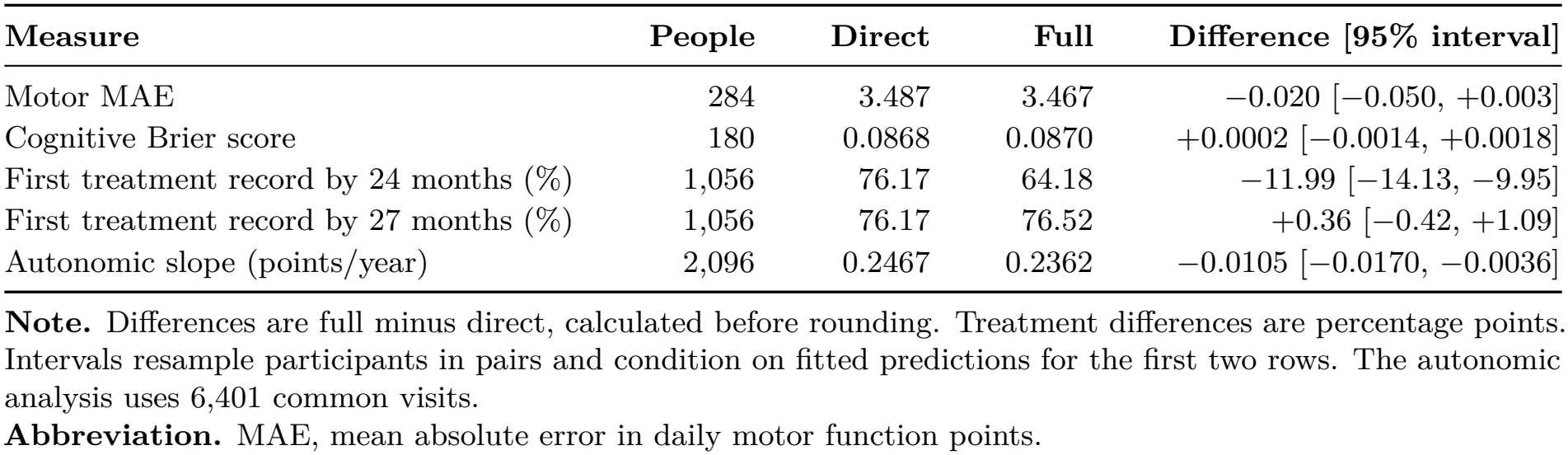
Paired estimates across prediction, treatment and symptom analyses.

**Table 4.** Successive preprocessing steps in the same test participants.

| **Task** | **Processing** | **Loss** | **AUC** | **Mean** | **Median** | **P95** |
|---|---|---|---|---|---|---|
| Motor | Direct | 3.487 | — | — | — | — |
|  | BMI only | 3.487 | — | 0.00 | 0.00 | 0.00 |
|  | Source and timing | 3.471 | — | 0.03 | 0.01 | 0.03 |
|  | Full workflow | 3.467 | — | 0.07 | 0.02 | 0.29 |
| Cognition | Direct | 0.0868 | 0.619 | — | — | — |
|  | BMI only | 0.0868 | 0.619 | 0.00 | 0.00 | 0.00 |
|  | Source and timing | 0.0863 | 0.620 | 0.22 | 0.05 | 0.89 |
|  | Full workflow | 0.0870 | 0.595 | 1.03 | 0.18 | 5.09 |

**Note.** Loss is mean absolute error for motor scores and Brier score for cognition. The final three columns give absolute changes from the direct prediction, in motor points or percentage points of cognitive risk. Each participant contributed one prediction per stage.
**Abbreviations.** AUC, area under the receiver operating characteristic curve. BMI, body mass index. P95, 95th percentile.

The source review identified one BMI based on an adult height recorded below 10 cm. The participant already lacked a defensible prediction origin, so the BMI check alone changed no predictions. With the remaining source and time checks, motor MAE fell from 3.487 to 3.471 points and the cognitive Brier score from 0.0868 to 0.0863. After type-specific imputation and recoding of handedness, motor MAE was 3.467 points and the Brier score was 0.0870 (Table 4).

Absolute changes in motor predictions had a median of 0.02 points, a mean of 0.07 and a 95th percentile of 0.29 (Figure 3). Absolute error decreased for 49.3% of test participants. For predicted cognitive risk, the median absolute change was 0.18 percentage points, the mean was 1.03 and the 95th percentile was 5.09.

**Figure 3.**
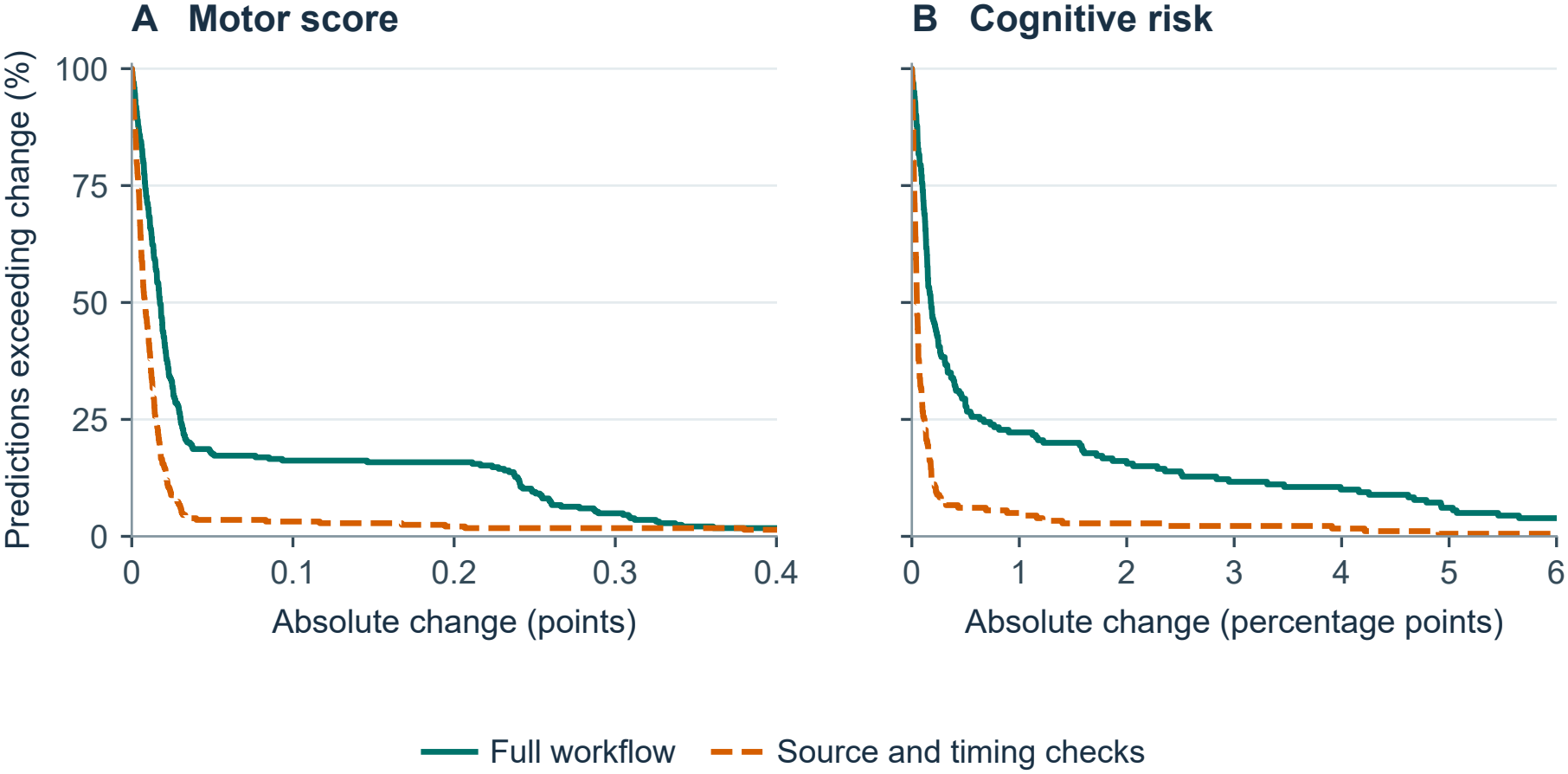
Changes in individual test predictions relative to direct extraction. Each curve gives the proportion of matched test participants whose absolute change exceeded the value on the horizontal axis. The axes extend to 0.4 motor points and 6 percentage points of cognitive risk. Participants with larger changes contribute to each proportion. The isolated body mass index check changed no predictions.

### 3.3 When treatment was first documented

The scheduled analysis included 1,122 participants and the full analysis included 1,056. In the common sample, 947 participants had a positive treatment record during follow-up under the scheduled approach and 945 under the full approach. The event or censoring time changed for 627 participants. The time moved later in 531 and earlier in 96.

By month 24, the estimated cumulative probability of first documentation was 76.17% by scheduled visit and 64.18% by verified form month (Figure 4). With the released indicator unchanged, using clinical visit months reduced the estimate by 11.65 percentage points to 64.51%. Verifying treatment status and using form months together reduced it by a further 0.34 percentage points. Of 784 people with a scheduled event by month 24, 124 had a verified event after that boundary. Of these, 115 had their first positive record in months 25–27 and nine later. No record moved across month 24 in the opposite direction.

**Figure 4.**
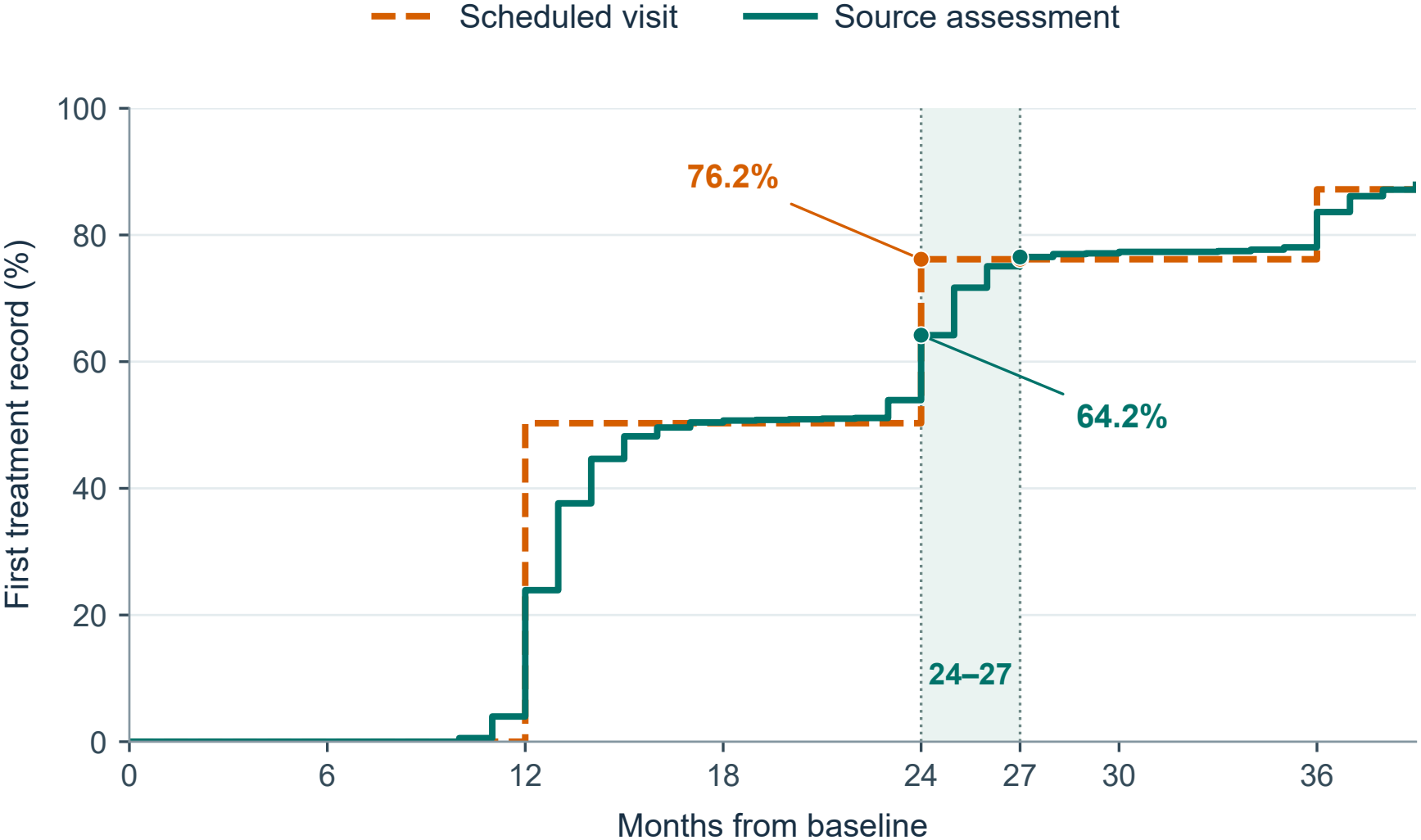
First annual treatment record under two time scales. The same 1,056 participants contributed to both Kaplan–Meier estimates. The scheduled curve places second-year observations at month 24. The source curve dates each treatment record by the form month (INFODT). Shading marks the interval from month 24 to month 27. The curves describe documentation at annual assessments.

By month 27, the paired difference had narrowed to +0.36 percentage points. Separately withholding negative treatment records with a positive dose left 997 eligible participants and yielded a month-24 estimate of 64.66%. This comparison also changed the risk set. Supplementary Table S5 gives event numbers and risk sets for each definition.

### 3.4 Autonomic symptom trajectories

Direct extraction included 6,525 visits in 2,128 prodromal participants. Some questionnaires linked to eligible visits were completed after July 2026. The full workflow excluded these forms and included 6,427 visits in 2,103 participants after all checks. With each workflow’s own sample the estimated annual increases were 0.242 and 0.247 points, respectively. In the 6,401 matched visits the estimate instead decreased from 0.247 to 0.236 points per year after preprocessing. Both estimates remained positive. The respective 95% intervals were 0.165 to 0.328 and 0.157 to 0.316 points per year.

On matched visits, the special-response rule changed five scores in four people. Keeping scheduled time and changing the scoring alone gave an annual slope of 0.2470 points, close to the direct estimate of 0.2467. Actual time differed from planned time for 2,675 matched visits, including 251 differences exceeding three months. The median observed span increased from 2.00 to 2.08 years. Supplementary Table S6 shows how the estimates changed as each rule was applied.

## 4 Discussion

Among the same 1,056 participants, the estimated probability of first treatment documentation was 11.99 percentage points lower with the full workflow at month 24 but 0.36 percentage points higher at month 27. Changing only the scheduled month to the clinical visit month accounted for 11.65 percentage points of the month-24 difference. For prediction, the apparent improvement in cognitive Brier score disappeared when we fixed the training and test participants and their outcomes. The paired difference in motor error was small. Both estimates of the autonomic trajectory indicated increasing symptoms.

### 4.1 The meaning of a second-year visit

Brumm and colleagues found that the estimated probability of reaching a progression milestone by two years was higher when they included interim PPMI visits alongside annual assessments [40]. Interim visits provided additional opportunities to detect a milestone. In our treatment analysis, both workflows used the same annual schedule. The scheduled analysis assigned every second-year visit to month 24, whereas the clinical visit dates spanned several months. Of the 124 participants whose first positive record moved beyond month 24 after verification, 115 had that record in months 25–27. This clustering just beyond the cutoff explains why the estimates were much closer by month 27.

The appropriate time scale depends on the scientific question. A study planning services for the second annual assessment may reasonably use the scheduled visit. An analysis of documentation within a fixed period needs the elapsed time. A study of the actual date of treatment initiation needs information about the intervening period, such as dated medication histories or a defensible interval between known states [23, 39]. The later dates here refer to documentation, and the underlying treatment may already have begun. Withholding negative treatment entries accompanied by a positive dose had a different consequence. This policy removed additional people from the risk set while changing the month-24 estimate comparatively little.

### 4.2 What a change in prediction error measures

A Brier score depends on how often the outcome occurs as well as on how closely the predicted risks track outcomes. All 16 impaired ratings in the full test sample were present in the paired comparison. Direct extraction included three additional positive outcomes in its own test sample. Because eligibility also changed the development sample, we cannot attribute the apparent improvement to these three outcomes alone. After matching, the Brier scores were nearly identical. The lower AUC point estimate for the full workflow (0.595 versus 0.619) warrants caution given the small number of impaired ratings.

For motor function, the matched workflows differed by only 0.020 points in mean absolute error. Individual errors fell for about half the test participants and rose for the rest. For cognition, the small difference in average loss coexisted with shifts of about five percentage points at the 95th percentile of the absolute change in predicted risk. Average loss and individual prediction changes address different questions [18]. The former measures accuracy against observed outcomes, whereas the latter describes how much a person’s estimate depends on the processing choices.

A single erroneous BMI can affect a fitted model through its influence on scaling and coefficient estimates [41]. Here the timing check had already removed the affected record from prediction. Conversely, choosing an eligible baseline measurement in place of a screening score changed the input even when both scores were plausible. These examples illustrate why the evidence supporting a measurement and its influence on a model warrant separate assessment [13, 14, 16]. An unchanged error estimate alone cannot establish that a measurement was valid at baseline.

### 4.3 Implications for analysis and reporting

For autonomic symptoms, a sum over 18 to 21 items can reflect both symptom burden and the number of questions answered. An omitted item contributes nothing to the sum even when the symptom is unknown. Applying the dictionary rule for 9 changed few scores among matched visits but could also make previously incomplete forms usable. In the separate samples, the final step changed both the eligible questionnaires and the time scale. On the same visits, the estimated increase was smaller with elapsed time than with planned time. Both slopes remained positive. The results concern a 21-item score in prodromal participants and have a different scope from full-questionnaire estimates in diagnosed PD [24].

For a treatment variable, the wording of the question determines what counts as a discrepancy. A dose summary may include drugs outside the categories asked about on the examination form. We retained a source-confirmed negative response for the specified treatment even with a positive dose. Replacing the recorded status with an inference from dose would change the endpoint. For prediction the corresponding question is whether that particular record was available at the decision time.

Other PPMI studies can apply the same principles of source verification, temporal alignment and task-specific eligibility. The appropriate measurement windows, however, depend on the research question. For example, an assessment at month 26 may provide a valid outcome for two-year prediction, but treatment first documented at that assessment would not count as documented by month 24.

For each field, report its source, unit, allowed dates, scoring rule and treatment of discrepancies. Specify which rules were fixed before the split and which quantities had to be estimated anew in each training subset. Give the numbers of people and visits affected. Supplementary Section S7 provides a template and a motor prediction example. A single-workflow study can report its decisions and sample directly. Paired comparisons show how estimates change with the procedure.

### 4.4 Limitations

We studied one release and selected tasks with known differences in record availability. The two prediction samples overlapped and shared a single fixed split for internal evaluation. Because we reviewed results from the same test set before deciding to omit missingness indicators, this test set could not independently validate that decision (Supplementary Section S3). We did not assess the workflow in an independent cohort [42]. Only 16 participants in the paired cognitive test sample had an impaired rating, limiting the precision of the discrimination estimates. The intervals for test losses condition on the split and fitted models. They exclude variation from model selection and refitting and do not establish equivalence.

We could verify assessment months but lacked independent completion dates for the full baseline visit. A clinical month preceding enrolment or visit start left the prediction origin unresolved for 208 people. Excluding them may have changed the population represented. Even with a plausible origin, we could not order measurements within a month or reconstruct exactly when every result became available. The direct comparator represents one reproducible approach whose frequency of use is unknown. Different exports can include corrections. Our data cannot establish the optimal measurement windows or the validity of every adaptation in Supplementary Section S8.

A negative treatment form could precede baseline by up to three months. Treatment in the intervening period could go undocumented until a later visit. The documentation analysis assumes independent censoring and cannot recover actual treatment initiation dates. The symptom slope summarises linear change over observed visits. Elapsed time accounts for unequal spacing, but attendance related to symptom severity could still affect the slope [43]. Matching addresses differences between observed samples and leaves selection due to missing outcomes unresolved. We assessed neither clinical decisions based on predictions nor a threshold for clinically meaningful change.

## 5 Conclusion

Using dated forms lowered the estimated probability of first treatment documentation by about 12 percentage points at month 24, with little difference by month 27. Autonomic symptoms increased under both time scales. For prediction, matching the training and test participants and their outcomes removed the apparent improvement in cognitive Brier score and left a small difference in motor error. Despite similar average prediction errors, the absolute change in predicted cognitive risk had a median of 0.18 percentage points and a 95th percentile of 5.09 percentage points. Reporting both the workflow-specific samples and the matched comparisons helps readers distinguish changes in eligibility from changes in predictive accuracy.

## 6 Declarations

### Ethics approval and consent to participate

The original PPMI study received ethics committee or institutional review board approval at each participating site. All participants provided written informed consent [1]. We used de-identified data made publicly available to qualified researchers under the PPMI Data Use Agreement. This secondary analysis did not require additional ethical approval.

### Data availability

Qualified researchers can apply online for PPMI data (RRID:SCR_006431). Access requires a signed Data Use Agreement and application approval. Supplementary Table S1 lists source versions and acquisition dates.

### Code availability

The preprocessing, analysis, verification, table-generation and plotting code for this study, together with synthetic tests, is publicly available at https://github.com/yuzhounh/ppmi-clinical-data-preprocessing.

### Patient and public involvement

Patients and the public had no role in designing, conducting or reporting this secondary analysis.

### Author contributions

Jing Wang conceived the study, developed the methodology, supervised the work and secured funding. Pengwei Wang curated the data, developed the software, performed formal analyses and drafted the manuscript. Yanfang Chen contributed to formal analysis and visualisation. Kunpeng Xia contributed to formal analysis, validation and visualisation. Jing Wang, Yanfang Chen and Kunpeng Xia reviewed and edited the manuscript.

### Use of generative artificial intelligence

OpenAI Codex assisted with analysis code, the workflow diagram, drafting and editing. The authors are responsible for the manuscript.

## Data Availability

Qualified researchers may apply for access to the PPMI data (RRID:SCR_006431) at https://www.ppmi-info.org/access-data-specimens/download-data. Access requires application approval and a signed Data Use Agreement. Supplementary Table S1 lists the data sources and acquisition dates. The analysis code and synthetic tests are available at https://github.com/yuzhounh/ppmi-clinical-data-preprocessing.

https://github.com/yuzhounh/ppmi-clinical-data-preprocessing

## Acknowledgements

We obtained data from the Parkinson’s Precision Medicine Initiative (PPMI) database (https://www.ppmiinf o.org/access-data-specimens/download-data, RRID:SCR_006431) on 29 September, 22 October, 16 November and 15 December 2026. The 22 October batch included the 10 August 2026 curated release. For up-to-date information on the study, visit https://www.ppmi-info.org. PPMI—a public-private partnership—is funded by the Michael J. Fox Foundation for Parkinson’s Research and funding partners, including AbbVie, Alamar Biosciences, Aligning Science Across Parkinson’s (ASAP), Arrowhead Pharma, Arvinas, AskBio, BIAL, BioArctic, Biohaven, BlueRock Therapeutics, Bristol Myers Squibb, Calico Labs, Capsida Biotherapeutics, Critical Path Institute, DaCapo Brainscience, Denali, Edmond J. Safra Foundation, Eli Lilly, Gain Therapeutics, GE Healthcare, Genentech, GSK, Insitro, Johnson & Johnson Innovative Medicine, Lundbeck, Merck, Neumora, Neuron23, Novartis, Olink, Regeneron, Roche, Sanofi, Tenvie, UCB, Vanqua Bio, Voyager Therapeutics, The Weston Family Foundation.

## Abbreviations

AUC: area under the receiver operating characteristic curve.
BMI: body mass index.
MAE: mean absolute error.
MDS-UPDRS II: Movement Disorder Society-sponsored revision of the Unified Parkinson’s Disease Rating Scale, Part II.
MoCA: Montreal Cognitive Assessment.
PD: Parkinson’s disease.
PPMI: Parkinson’s Precision Medicine Initiative.
SCOPA-AUT: Scales for Outcomes in Parkinson’s Disease–Autonomic Dysfunction.

