## Supplementary Materials for "A reusable workflow for preprocessing PPMI clinical data and its impact on prediction and longitudinal analysis"

#### S1 Source tables and visit structure

The 10 August 2026 curated release of the Parkinson's Precision Medicine Initiative (PPMI) defined the analysis panel. We used sheet 20260810 and its Data dictionary. Cohort 1 comprised participants with Parkinson's disease (PD) and cohort 4 the prodromal group. Both workflows retained clinical visits through July 2026 by `visit_date`, excluding three PD and five prodromal baseline rows. A linked assessment could occur later. The full workflow also required the outcome form, treatment record or symptom questionnaire to be dated by July 2026.

**Table S1. Source records, release or export dates and acquisition batches**

| Source | Release/export | Acquired | Use |
| --- | --- | --- | --- |
| Curated data and dictionary | 10 Aug 2026 | 22 Oct 2026 | Participant and visit keys, cohort, visit month, ages, demographic fields, scores, dose and treatment status. |
| Enrolment, visit start and coding | 29 Sep 2026 | 29 Sep 2026 | Participant Status, Baseline Visit Start, annotated dictionary and code list. |
| Cognitive categorisation | 29 Sep 2026 | 29 Sep 2026 | Investigator rating and assessment month at baseline and follow-up. |
| Montreal Cognitive Assessment (MoCA) | 29 Sep 2026 | 29 Sep 2026 | Baseline or screening responses and assessment month. |
| Depression, sleepiness and anxiety questionnaires | 21 Oct 2026 | 22 Oct 2026 | Item responses, reverse scoring, completeness and timing. |
| Vital signs | 16 Nov 2026 | 16 Nov 2026 | Height in centimetres, weight in kilograms and assessment month. |
| Motor questionnaires and examinations | 16 Nov 2026 | 16 Nov 2026 | Daily motor function items and records of dopaminergic treatment or deep brain stimulation. |
| Autonomic questionnaire | 16 Nov 2026 | 16 Nov 2026 | Nonsexual symptom items and dates at baseline and the first three annual visits. |
| Diagnosis and drug history | 14 Dec 2026 | 15 Dec 2026 | PD Diagnosis History, archived PD Features and Use of PD Medication, and the dose log. |

**Note.** The first date identifies the curated release or form export. The second gives the acquisition batch for the copy used here. Neither date is a participant's measurement date. Later exports could reflect amendments, but only participants and visits in the fixed panel were eligible.

V04, V06, V08, V10 and V12 represented years one to five and V13 to V23 years six to sixteen. We linked records by participant (`PATNO`) and visit (`EVENT_ID`) after checking for duplicate curated keys. We used calendar-month differences. Baseline Visit Start supplied a start month for 600 of the 1,681 PD participants. The clinical visit status dictionary distinguished the last assessment from the visit start, but we lacked the independent completion records. We did not substitute online visits or infer completion from the last available predictor. The clinical month preceded enrolment alone in 164 participants, the start alone in two, and both in 42. We used the clinical month for the other 1,473 participants.

### S2 Field definitions and actions

Both approaches excluded information known to postdate the prediction month. In the full workflow, baseline forms had to fall in months $-3$ to 0. For MoCA alone, we allowed a screening form in months $-6$ to 0 if the baseline form was absent, outside its window or unscorable. An unresolved conflict did not count as absence. Section S5 gives the separate window for the symptom trajectory.

**Table S2. Decisions for individual variables in the full workflow**

| Field | Definition and action |
| --- | --- |
| Age and duration | Use age at the visit. Subtract diagnosis or onset age for the corresponding interval. Compare source months before withholding apparent reversals. Check intervals above 40 years against dated records. |
| Sex, education and handedness | Accept sex codes 0 and 1, education in whole years from 0 to 20, and handedness codes 1, 2 and 3. Retain the release’s education ceiling. For regression, use right-handedness as the reference. |
| Body mass index (BMI) | Recalculate weight divided by squared height in metres. Require agreement within 0.1 $kg/m^2$, positive weight and source height of 100–250 cm for this application. Do not substitute a new unit on the basis of magnitude alone. |
| Depression | Sum 15 binary responses. Count negative responses on the five positively worded items and positive responses on the other ten. |
| Daytime sleepiness | Require all eight item scores, each an integer between 0 and 3. |
| State anxiety | Require all 20 responses, each from 1 to 4. Reverse items 1, 2, 5, 8, 10, 11, 15, 16, 19 and 20. Require a total between 20 and 80. |
| MoCA | Sum 26 fields. The maxima are 3 for serial subtraction and 2 each for sentence repetition and abstraction. The other fields are binary. If education is at most 12 years and the raw total is below 30, add one point. The released score is already adjusted. Prefer an eligible baseline form. |
| Daily motor function | Require 13 complete integer item scores of 0–4 for Part II of the Movement Disorder Society-sponsored revision of the Unified Parkinson’s Disease Rating Scale. The permissible total is 0–52. |
| Cognitive outcome | On the routine page (`COGCATG`), accept 1 as normal and 2 or 3 as impaired. Require code 1 at baseline. Unknown status does not supply a label. |
| Treatment | Check `PDTRTMNT` against the medication and stimulation responses when available. Use the most recent eligible baseline state. Require a unique month for each follow-up record. |
| Nonsexual autonomic score | Sum items 1–21 only. Retain scores 0–3 and assign 3 points to code 9. Require all 21 scores and the timing checks in Section S5. |

**Note.** The 20260810 Data dictionary gives the MoCA rule in cell I241, the treatment indicator in row 294 and the autonomic scoring rule in cell I348. We checked agreement for the same measurement. Selecting a different eligible MoCA assessment could change a released score. We did not replace missing released scores. The windows and review thresholds apply to this study.

We checked the recorded height and weight underlying an extreme BMI. The participant was ineligible for prediction on timing grounds, so the isolated BMI check produced no change in the paired analysis. Of 19 apparent reversals between symptom onset and diagnosis, 14 fell in the same month. The assigned day of onset could account for an apparent reversal within one month. We withheld symptom duration for the five cross-month reversals. Dated records supported one interval longer than 40 years.

The examination indicator covers specified dopaminergic drugs or deep brain stimulation. An affirmative answer to either question supported a positive state. Two negative answers supported a negative state. If the responses were inconclusive, we used the harmonised indicator when available. An unexplained conflict with the release made the state unavailable. Under the 29 September 2026 annotated code list, earlier forms with other medication alone (`PD_MED_USE` = 3) and an empty `DBS_STATUS` map to `PDTRTMNT` = 0. We used the medication log to check product names and treatment intervals.

Among the 1,473 patients with a prediction origin, 54 had a negative treatment indicator and a positive dose. All 54 had a usable negative indicator after source checks. The archived form recorded only other medication in the same month for 30. These counts describe the information available for interpretation. A product name or a shared month alone cannot establish indication or day-level order.

### S3 Predictive model inputs and comparison

**Table S3. Missing entries and changes before statistical imputation**

| Predictor | M direct | M full | M changed | C direct | C full | C changed |
|---|---:|---:|---:|---:|---:|---:|
| Age | 0 | 0 | 264 | 0 | 0 | 206 |
| Years after diagnosis | 1 | 1 | 263 | 1 | 1 | 205 |
| Years after first symptoms | 12 | 14 | 262 | 6 | 9 | 205 |
| Sex | 0 | 0 | 0 | 0 | 0 | 0 |
| Education | 0 | 0 | 0 | 0 | 0 | 0 |
| Handedness | 0 | 0 | 0 | 0 | 0 | 0 |
| Body mass index | 14 | 15 | 1 | 8 | 9 | 1 |
| Depression | 9 | 9 | 0 | 3 | 3 | 0 |
| Sleepiness | 8 | 8 | 0 | 3 | 3 | 0 |
| State anxiety | 9 | 10 | 1 | 3 | 4 | 1 |
| Treatment status | 4 | 5 | 1 | 1 | 2 | 1 |
| Cognitive screen | 4 | 9 | 20 | 4 | 9 | 20 |
| Motor score | 6 | 7 | 1 | 3 | 4 | 1 |
| All fields | 67 | 78 | 813 | 32 | 44 | 640 |

**Note.** M denotes 983 matched motor participants and C denotes 633 matched cognitive participants. Both groups include training and test participants. Direct and full count missing entries after applying the shared deadline and each workflow's checks. Changed counts entries that differed in availability or by at least $10^{-8}$ in observed value before encoding and imputation.

Direct extraction used enrolment age, diagnosis-to-enrolment duration and enrolment age minus age at symptom onset. We used the median of each training column and retained the numeric codes for right, left and mixed handedness (1, 2 and 3). The intermediate stages used the same transformation. In the full workflow we imputed sex, treatment and handedness using training modes, breaking ties with the lowest code. Continuous variables used training medians. We then replaced the handedness code with two binary columns for left and mixed handedness, using right-handedness as the reference. These two columns and the other 12 clinical inputs formed the 14-column design matrix. We omitted missingness indicators because few participants lacked any given predictor (Table S3), making it difficult to estimate the corresponding coefficients reliably; this input representation was selected after retrospective internal comparison on the same split rather than locked before examining test results.

For each design we centred model columns on their training means and scaled by their training population standard deviations. A zero training standard deviation was replaced by one. We used an unpenalised intercept. The motor objective was residual sum of squares plus ten times the sum of squared coefficients. For cognitive status we used logistic regression with an L2 penalty and inverse regularisation strength of 0.1. We used no class weighting. The penalty parameters were identical at all four stages.

**Table S4. Internal validation and fixed test performance for each prediction sample**

| Task | Analysis | Train | Test | CV loss | Obs. | Pred. | Loss | AUC |
| --- | --- | ---: | ---: | ---: | ---: | ---: | ---: | ---: |
| Motor | Direct | 742 | 302 | 3.5318 | 7.9437 | 8.1317 | 3.4823 | — |
| | Full | 699 | 285 | 3.4785 | 8.0316 | 8.0674 | 3.4702 | — |
| | Paired direct | 699 | 284 | 3.4758 | 8.0246 | 8.0965 | 3.4871 | — |
| | Paired full | 699 | 284 | 3.4785 | 8.0246 | 8.0763 | 3.4668 | — |
| Cognition | Direct | 479 | 192 | 0.1021 | 0.0990 | 0.1093 | 0.0928 | 0.658 |
| | Full | 453 | 181 | 0.0994 | 0.0884 | 0.1035 | 0.0866 | 0.596 |
| | Paired direct | 453 | 180 | 0.0985 | 0.0889 | 0.1046 | 0.0868 | 0.619 |
| | Paired full | 453 | 180 | 0.0994 | 0.0889 | 0.1037 | 0.0870 | 0.595 |

**Note.** Train and Test give participant counts. CV loss uses five-fold out-of-fold predictions within training. The remaining columns use the fixed test set. Obs. and Pred. give observed and predicted means. Loss denotes motor mean absolute error or cognitive Brier score. AUC denotes area under the receiver operating characteristic curve. Paired rows use identical training and test participants and target records.

We sorted the 1,681 baseline identifiers as strings and used a single unstratified random split (seed 42100), reserving 505 participants for testing. We assigned the remaining 1,176 to five shuffled folds in identifier order (seed 42101). Task eligibility and matching restricted these partitions without reassigning participants. We estimated imputation values and standardisation parameters from scratch within each four-fold training subset. After internal validation we repeated all fitting steps on the complete training sample for that procedure and applied the fitted transformations and model to its test participants. The same sequence was repeated in the matched samples.

#### S4 Treatment records and elapsed time

Both approaches required a negative baseline indicator and known follow-up status. The full workflow also required a concordant baseline form in months $-3$ to 0. Follow-up started at the clinical baseline visit, even when the form was earlier. Of 1,231 people with a released negative baseline indicator, 1,122 contributed a subsequent annual record. Source and date checks gave 1,158 eligible baseline records and 1,056 with follow-up. Excluding negative states accompanied by a positive dose left 1,103 at baseline and 997 with follow-up.

We assigned an event to the first positive annual assessment. Without a positive record, the last valid state supplied the censoring time. We excluded follow-up times at or before baseline. When two annual forms shared an elapsed month we required consistent states. The visit-month calculation uses dates from the curated clinical rows. The full workflow uses `INFODT` on the motor examination form for the treatment record. We used the recorded treatment indicator. Neither the motor test score nor its examination date (`EXAMDT`) defined the event.

In the paired sample, 784 people had a positive record by scheduled month 24. By form month, 660 had a positive record by month 24 and 775 by month 27. The Kaplan–Meier estimates

**Table S5. First positive annual treatment record by time scale and source**

| Set | Rule | People | Events | Risk 24 | Risk 27 | At 24 | At 27 |
|---|---|---:|---:|---:|---:|---:|---:|
| Paired | Scheduled | 1,056 | 947 | 486 | 190 | 76.17 | 76.17 |
| | Visit month | 1,056 | 947 | 453 | 218 | 64.51 | 76.90 |
| | Full workflow | 1,056 | 945 | 454 | 221 | 64.18 | 76.52 |
| Own | Scheduled | 1,122 | 999 | 513 | 202 | 76.00 | 76.00 |
| | Visit month | 1,122 | 999 | 481 | 237 | 64.11 | 76.51 |
| | Full workflow | 1,056 | 945 | 454 | 221 | 64.18 | 76.52 |
| | Dose exclusion | 997 | 901 | 427 | 209 | 64.66 | 76.71 |

**Note.** The Events column counts first positive records over all available follow-up. Risk 24 and Risk 27 give the numbers at risk immediately before each month. The last two columns show cumulative Kaplan–Meier percentages. Paired rows have the same participants at entry. Each Own row uses its own eligible sample. We calculated differences before rounding the estimates.

account for censoring before each time point.

#### S5 Autonomic symptom scoring and follow-up

We sought matching SCOPA-AUT forms for 7,393 scheduled records from 2,930 prodromal participants through the third annual visit. On items 1–21, the observed responses of 9 concerned urinary symptoms. We recoded 9 to 3 before checking completeness. In Table S6, the Direct, Recode 9 and Complete scores rows under Own applied the July 2026 cutoff to clinical visits alone. Each included some later questionnaires. The full workflow also required a form month within three months of the visit and by July 2026. Follow-up forms had to postdate the baseline form. We excluded ambiguous repeated months. All 6,401 matched questionnaires met the form-date cutoff.

**Table S6. Scoring, observation requirements and autonomic symptom slopes**

| Set | Rule | People | Visits | Baseline | Span | Slope |
|---|---|---:|---:|---:|---:|---:|
| Paired | Direct | 2,096 | 6,401 | 9.102 | 2.00 | 0.2467 |
| | Scoring only | 2,096 | 6,401 | 9.107 | 2.00 | 0.2470 |
| | Full workflow | 2,096 | 6,401 | 9.107 | 2.08 | 0.2362 |
| Own | Direct | 2,128 | 6,525 | 9.105 | 2.00 | 0.2419 |
| | Recode 9 | 2,135 | 6,552 | 9.150 | 2.00 | 0.2525 |
| | Complete scores | 2,132 | 6,534 | 9.151 | 2.00 | 0.2564 |
| | Full workflow | 2,103 | 6,427 | 9.147 | 2.08 | 0.2471 |

**Note.** Baseline is the mean nonsexual score and span the median interval in years. Slopes are points per year. Recoding retains the 18-item minimum. Complete scores require 21 items. In paired rows, scoring alone uses scheduled time. In the separate samples (Own), the final step changes both date eligibility and the time scale.

For person $i$ at visit $j$, let $t_{ij}$ be years since baseline and $s_{ij}$ the observed score. Subtracting the corresponding within-person means gives the common slope

$$\widehat{\beta} = \frac{\sum_{i,j}(t_{ij} - \bar{t}_i)(s_{ij} - \bar{s}_i)}{\sum_{i,j}(t_{ij} - \bar{t}_i)^2}.$$

In the paired comparison each participant retained the same baseline and later visits under both time scales. For the workflow-specific comparison, eligibility and available visits were redetermined after each step. Differences in the set of visits can change the contribution of a person to both sums.

#### S6 Reproducibility and numerical verification

We used Python 3.14.6, NumPy 2.4.6, pandas 3.0.3, SciPy 1.18.0 and scikit-learn 1.9.0. We checked product-limit estimates with lifelines 0.30.0. We drew 2,000 bootstrap samples per outcome with seeds 42410, 42411, 42420 and 42421 for the motor, cognitive, treatment and symptom analyses, respectively. Each contrast used the same resampled individuals for both procedures. We resampled paired test losses for prediction and repeated the time-to-event and slope estimations for each participant resample.

We independently checked the split, the five internal folds and the transformations for all 36 fits per prediction task. A singular-value solution for ridge regression and Newton iterations for logistic regression reproduced predictions to within $10^{-11}$ points and $10^{-6}$ probability units, respectively. The 14 treatment estimates agreed to within $10^{-10}$. Pairwise time differences reproduced the three matched slopes to within $10^{-11}$ points per year. These checks address numerical consistency on the same data.

#### S7 Applying the workflow in another study

Begin with the intended use of each observation. A form date matters when a value has to be known by a particular time. A study describing a scheduled visit may use its label alone. Table S7 gives a reporting template, followed by an example from the motor task. Tables S8–S10 describe the fields, discrepancies and time definitions. Section S8 covers additional applications.

##### Which decisions require training data?

**Before splitting.** Harmonise units, link visits, apply fixed scoring keys and record which fields are missing and why. For each predictor, identify the latest time at which a value can become available. For repeated predictions, reconstruct the history separately at every decision time. Keep all records of a participant in one partition when evaluating predictions for new people.

**Coding example.** A dictionary can establish which categories exist and which category serves as the reference. With right-handedness as the reference, the two columns for left and mixed handedness are $(0, 0)$ for right, $(1, 0)$ for left and $(0, 1)$ for mixed. Assigning $(0, 0)$ to a missing response would classify the participant as right-handed. We imputed the category using the training mode before encoding it. For an ordered variable, specify whether each step has the same effect on the model scale.

**After splitting.** Use training data alone to estimate imputation and scaling parameters. This also applies when identifying categories from the sample, combining rare levels, choosing percentile cutoffs or removing columns by their observed missingness or variance. A rule that uses no outcomes can still depend on the distribution of predictors in the test set.

**Table S7. Reporting template for an application or a comparison of procedures**

| Item | Information to supply |
| --- | --- |
| *For a study using one procedure* | |
| Population | Give the release, dictionary, retrieval and export dates, cohort, unit of analysis, entry criteria, time origin and end of observation. |
| Linkage | Name keys, date fields, precision, source priority and duplicate rules. Specify the window and whether visits or valid scores were selected first. |
| Measurements | State each field's role, unit, legal values, special codes and completion rule. Group fields with identical rules and describe exceptions. |
| Decision record | Retain the source field and value, evidence, reason, action and affected derived variables. Identify the analysis step that used the result. Keep individual records in the authorised workspace. |
| Analysis | Specify how missing predictors, unobserved outcomes or censoring were handled. For prediction, state the input deadline, outcome origin, partitioning unit and where transformations were fitted. |
| Sample | Give the number of eligible people and, where relevant, visits or events. Report how many observations a consequential rule affected and identify the denominator. |
| *Additional information when the study compares procedures* | |
| Comparison | Give each procedure's sample and the overlap. State what was held fixed, what could change and whether models were refitted. Report differences with their units and uncertainty. |

**Note.** An application can cite the workflow and describe the components it used. The comparison row applies only when evaluating alternative procedures.

**During internal validation.** For each fold, start with the original eligible predictors before statistical imputation. Fit all data-dependent transformations, including any feature selection or dimensionality reduction, in the training subset. Apply the fitted transformations unchanged to the validation subset. Do not carry the fitted values from one fold to the next.

**At final testing.** Once the procedure is fixed, re-estimate its parameters on all eligible training participants and apply them to the reserved test participants. Report development and test counts separately. In a paired comparison, use the same training participants to refit both models and the same test participants to compare their errors. When eligibility differs, also report how many people each approach could evaluate on its own.

#### Worked example for two-year motor prediction

We retained 1,681 PD baseline records through July 2026 from the 10 August 2026 release. Of these, 1,473 had a usable prediction origin. We linked annual questionnaires by participant and event, verified the released total against all 13 motor items and required a questionnaire dated by July 2026. Within months 21–27, we excluded months with multiple eligible visits and selected the assessment closest to month 24, taking the earlier month in a tie. This yielded 984 participants with observed outcomes.

Of the 1,473 participants with a usable origin, 30 lacked a released BMI, 12 had a later measurement and two had an earlier measurement outside the window. We imputed predictors and standardised inputs within each training fold. After refitting the full workflow on 699 participants, motor mean absolute error was 3.470 points among 285 test participants. Matching both workflows retained 699 training and 284 test participants. The full model had a mean absolute error of 3.467 points in the matched test sample.

**Table S8. Selected PPMI fields and the decisions they support**

| Decision | Fields in these exports | Use in the examples |
| --- | --- | --- |
| Link records | `PATNO`, `EVENT_ID`, `COHORT` | Select the enrolment cohort. Link by person and event, then check the measurement month. |
| Date a visit | `visit_date`, `INFODT` | Distinguish the curated visit month from the date field on each assessment form. |
| Define age and duration | `age`, `age_at_visit`, `ageonset`, `agediag`, `duration_yrs` | Use enrolment or visit age according to the origin. Subtract onset or diagnosis age in years as appropriate. |
| Encode predictors | `SEX`, `EDUCYRS`, `handed` | Check legal codes and the education ceiling. Use indicator columns for unordered handedness in the full model. |
| Check BMI | `BMI`, `HTCM`, `WGTKG` | Convert centimetres to metres and recompute the ratio in $kg/m^2$. Check both source measurements. |
| Verify scales | `gds`, `ess`, `stai_state`, `moca`, `updrs2_score` | Check complete item sets and scoring keys in Table S2. Apply the education adjustment once. |
| Classify cognition | `cogstate`, `COGSTATE` | Match the released classification to the investigator form. Only codes 1, 2 and 3 supply a status. |
| Identify treatment | `PDTRTMNT`, `LEDD` | Separate the recorded treatment state from dose. Decide how to handle a discrepancy according to the role of the state. |
| Score symptoms | `SCAU1` to `SCAU21` | Apply the item-specific rule for 9 before checking completeness. The score excludes sexual-function items. |

**Note.** Field names refer to Table S1. Consult the dictionary for the release being analysed. These examples cover the selected clinical fields.

#### Deciding which observations to use

The same visit can supply a valid outcome and an unusable predictor. Record the decision for the field in question before determining eligibility for the analysis. Table S9 illustrates how to act on the available evidence. Table S10 shows how a time definition changes which observations answer the question.

**Table S9. How evidence about a value determines the action**

| Finding | Evidence to check | Action |
| --- | --- | --- |
| Confirmed error | A recorded adult height below 10 cm reproduced the extreme BMI. | Withhold the ratio when the true height cannot be recovered. Preserve the other observations. |
| Different definitions | A negative treatment indicator accompanies a positive dose. | Check the form version and medication class. Use a verified response for the specified treatment and record any remaining uncertainty. |
| Valid but outside the window | The questionnaire is linked to baseline but dated in the next month. | Omit it for a prediction at baseline. It may still describe a later assessment. |
| Unusual but supported | The source, units and applicable checks support an extreme measurement. | Retain it. A tail percentile can prompt a check but supplies no replacement value. |
| Missing or special response | A blank cell and an item with a defined special code can have different meanings. | Apply the item key first. Keep unobserved outcomes distinct from negative outcomes. |

**Note.** The thresholds in Table S2 describe this study. Preserve the evidence for a decision separately from the value passed to the analysis.

**Table S10. Choosing the time scale from the study question**

| Question | Time definition | Consequence for record selection |
| --- | --- | --- |
| What was recorded at the second annual visit? | Scheduled event V06. | The visit can qualify even if its assessment took place after month 24. |
| What could be predicted at baseline? | Clinical month as the common proxy after checking enrolment and visit start. | Use months $-3$ to 0 for baseline forms and $-6$ to 0 for eligible screening MoCA. Select outcomes in months 21–27. |
| Was treatment documented by month 24? | Start at the clinical baseline month. A negative baseline form may precede it by up to three months. | Use the first positive annual form month. If no positive is recorded, censor at the last known status. |
| How fast did symptoms change? | Years since the baseline questionnaire. | Use elapsed months divided by 12. Retain a baseline and at least one later score. |

**Note.** A positive assessment in month 25 can answer the first question and fall outside the third. Month-level dates cannot order events within a month.

**Worked decision record.** The released BMI agreed with the ratio calculated from height and weight. The calculation reproduced an error because the recorded adult height was below 10 cm. We marked the value unusable and checked eligibility separately. This participant lacked a reliable prediction origin, so neither prediction model used the record. The isolated BMI check therefore left the predictions unchanged.

### S8 Adapting the workflow to other study questions

Sections S1–S6 document the four analyses. Tables S11–S16 draw on the 10 August 2026 dictionary and illustrate decisions that arise in other applications. Each page identifies the choices made in this study. The remaining examples are guidance for study design. Any numerical scenarios used to explain a rule are hypothetical.

#### Defining a score or a cognitive outcome

**Table S11. Clinical scores, investigator ratings and derived cognitive outcomes**

| Measure | Source or construction | Decision for analysis |
|---|---|---|
| Cognitive screening | Montreal Cognitive Assessment (MoCA), with the education adjustment in Table S2. | Identify whether the released score already includes the adjustment. If applying a threshold, state its value, direction and treatment of scores at the boundary. |
| Investigator rating | Curated `cogstate` and form field `COGSTATE`. Codes 1, 2 and 3 denote normal cognition, mild cognitive impairment and dementia. | For the verified task we used the routine page `COGCATG`, excluded retrospective entries (`COGCATR`) and compared 2 or 3 with 1 among people rated 1 at baseline. |
| Test-based indicator | `MCI_testscores` uses at least two low scores among six standardised measurements. | State whether the indicator was read directly or reconstructed. Check the version of the norms and adjustments already applied to each score. |
| Mood and sleep | Depression, daytime sleepiness and state anxiety use different response ranges and scoring keys (Table S2). | Resolve reverse scoring before summation. Identify the subscale and version. A state anxiety score and a trait score measure different constructs. |
| Autonomic symptoms | The release treats a response of 9 as 3 points on items 1–21 and 0 points on items 22–25. | Specify the item set and completion rule. Our full workflow required all 21 nonsexual items after recoding. The direct comparison required 18 and treated 9 as missing. |
| Olfaction | For the 40-item smell test in this release, the scoring algorithm assigns one point per missing response for one or two omissions. More omissions leave the total missing. | Distinguish substitutions already made by the source from statistical imputation fitted by an investigator. |

**Basis.** The release dictionary defines the codes and scoring keys. We used the investigator rating and the 21-item symptom score. The six-score indicator and smell test illustrate other dictionary entries.

The six-score rule uses standardised fields. The cutoffs are 35 or less for total recall (`DVT_TOTAL_RECALL`), recognition discrimination (`DVT_RECOG_DISC_INDEX`), animal fluency (`DVT_SFTANIM`) and symbol digit performance (`DVT_SDM`), and 6 or less for line orientation (`DVS_JLO_MSSAE`) and letter–number sequencing (`DVS_LNS`). These cutoffs do not apply to raw scores. For concurrent prediction of a test-defined outcome, identify and remove inputs that directly encode the answer unless the purpose is explicitly to reproduce that rule. A baseline score used to predict a later assessment has a different temporal role.

#### Separating treatment documentation from motor testing

The Movement Disorder Society-sponsored revision of the Unified Parkinson’s Disease Rating Scale (MDS-UPDRS) separates reports of daily experiences from examination findings and motor complications. An examination form may record treatment even when the motor total is unavailable. For the treatment analysis we needed the recorded state and its form month. We did not use motor examination scores to infer whether treatment had begun.

**Table S12. Selecting an MDS-UPDRS measure and resolving treatment state**

| **Purpose** | **Relevant information** | **Selection or check** |
| --- | --- | --- |
| Daily experiences | MDS-UPDRS I covers nonmotor experiences and MDS-UPDRS II covers motor experiences. Each has 13 ratings and a range of 0–52. | Combine the required sources for the chosen part. We checked all 13 patient ratings for MDS-UPDRS II. A motor examination cannot replace a missing daily function score. |
| Motor examination | MDS-UPDRS III contains 33 ratings, including separate sides or body sites, with a total of 0–132. | Check the state and date before summing. For a complete score require all ratings to be integers from 0 to 4. Map an unable-to-rate code such as 101 to missing where the dictionary defines it that way. |
| Motor complications | MDS-UPDRS IV has six ratings and a range of 0–24. | Check whether the assessment was applicable and administered. Distinguish six observed zeros from an absent form. |
| Treatment documentation | `PDTRTMNT` records specified dopaminergic medication or deep brain stimulation. `LEDD` describes daily dose. | We dated documentation by `INFODT`. We retained verified negative indicators despite positive doses and examined a separate exclusion rule for event analysis. |
| State during testing | Check `PDSTATE`, `OFFEXAM`, `ONEXAM`, treatment information and page identifiers. Older exports may use `NUPDR3OF` or `NUPDR3ON`. | Read the codes against the form version. For an OFF or untreated endpoint, accept a supported OFF examination or an eligible untreated examination. Leave unresolved states unknown. |
| Multiple examinations | `EXAMDT` identifies the examination date. A visit can include both OFF and ON testing. | Keep the states separate. Check repeated examinations within the required state before applying the prespecified tie rule. Document any permitted discrepancy between examination and form dates. |

**Basis.** The dictionary and examination forms distinguish treatment from testing state. We analysed daily motor function and treatment documentation. The OFF and ON selection rules illustrate a separate examination task.

In this release, `updrs3_score` includes OFF or untreated scores and `updrs3_score_on` includes ON or untreated scores. Both columns can therefore be populated for an untreated person. To identify a paired OFF and ON examination, establish the presence of two distinct examinations from the source records before calculating any difference.

#### Choosing dates and selecting a target visit

A reference date locates the observation of interest. The input deadline determines which predictors could be used. The time origin for the outcome determines the horizon. These dates can coincide, as in a baseline prediction, or differ, as in an analysis that allows clinical assessments after an imaging visit.

**Table S13. Dates, eligible visits and completeness of follow-up**

| Decision | Example | Implication |
| --- | --- | --- |
| Enrolment or baseline | Enrolment age may precede the age at the formal baseline visit. | Define the origin for age and duration consistently. State whether duration starts at symptom onset or diagnosis. |
| Prediction at a scan | Use the end of the scan month as the decision time and select the latest valid assessment in months $-3$ to 0. | Exclude subsequent observations. Month-level dates cannot establish the sequence of tests within that month. |
| Prediction after a window | Permit clinical assessments in months $-3$ to $+3$ around a scan, keeping the outcome anchored to the scan. | The information deadline is month $+3$. A target at month 24 from the scan is then 21 months from the deadline. Check eligibility at the decision time. |
| Concurrent association | Select the closest assessment on either side of a scan within a defined window. | A later assessment can describe the period around a scan. It cannot support a claim that the score was known at scanning. |
| Target selection | Select the nearest valid score, or select a visit first and then inspect its score. | Specify eligible visit types, date field, window, tie rule, duplicate handling and whether another month can replace an unusable choice. |
| Calendar opportunity | Compare the last month in the target window with the administrative cutoff. | Distinguish a window still open from a completed window with no observed outcome. Account separately for withdrawal, death or an uncertain stop date. |

**Basis.** The full prediction analyses used valid annual assessments in months 21–27 and accepted an observed outcome before the window closed. Scan windows and the numerical scenario below illustrate other design choices.

**Example of selection order.** Suppose eligible visits took place at months 23, 24 and 26. The scores at months 23 and 26 were 8 and 10, respectively. The month 24 score was missing. Selecting the visit closest to month 24 first leaves the outcome unknown. Selecting among valid scores first gives 8. Our full workflow follows the latter order. It removes months containing multiple eligible visits before choosing the closest remaining month, favouring the earlier month in a tie. Direct extraction uses the scheduled second-year visit.

A separate design could require the full window to have elapsed for everyone. Someone observed in month 23 with follow-up available only through month 25 would then be excluded despite having a measured outcome. State which rule defines the denominator before describing missingness.

#### Preserving missingness and constructing a history

A participant may have no visit, attend without completing a particular scale, or supply a score that cannot be used for the current question. These situations have different implications for a history. The distinction needs to be made before replacing missing predictors or reducing several records to one row.

**Table S14. Missing values, duplicate records and repeated predictions**

| Situation | Evidence to retain | Action for the analysis |
| --- | --- | --- |
| No visit row | Release, schedule, cohort and available attendance evidence. | Record absence from the extract. Classify a visit as missed or unscheduled only if supporting information permits. |
| Visit without a value | Whether the field applied, whether the form was administered and any reason code. | Keep structural omissions distinct from unanswered items, failed checks and valid zero values. |
| Unusable value | Original unit, code, form month, validity check and reason for exclusion. | Withhold the affected field and review its derived variables. Preserve usable measurements from the same visit. |
| Duplicate forms | Participant, event, date, relevant state, item responses or total, and assay or specimen identifiers when applicable. | Combine only records that agree on all information needed for the task. For an item endpoint, equal totals alone are insufficient. Keep different testing states or assay runs separate until resolved. |
| Incomplete predictors | Eligibility before imputation, fields requiring observed values, and the unit used for fitting. | For complete cases report exclusions. For native missing-value handling identify accepted fields. Fit statistical imputers and scaling parameters using training data alone. |
| Unobserved outcome | Date window, eligible visits, stop information and last evaluable state. | For evaluation against measured outcomes, retain the reason a label was unavailable. For time-to-event studies apply the specified censoring or competing-event rule. |
| Repeated predictions | Participant, current decision time, history start and each measurement's availability. | Construct each row from information available by its own deadline. For evaluation in new people, keep every row of a participant in one partition. |

**Basis.** We checked source duplicates before modelling and fitted prediction transformations within training folds. Repeated predictions and the history below are design examples.

**Example of a history.** Suppose a prediction is made at month 18. The score was 6 at month 6 and 8 at month 12. A visit at month 15 supplied no score. Excluding baseline and the current visit, there are three visits and two scores. The last score is 8, the mean is 7, the time since the last score is six months and the observed span is six months. The most recent visit was only three months ago.

For a rate of change, require distinct observation times and express the interval in the stated unit. With a single measurement a last value exists but a slope does not. With no observations the count is zero and the score summaries remain missing. Specify whether repeated predictions receive equal weight per visit or per participant.

#### Determining a composite event and its risk set

For an endpoint made up of several criteria, ask whether the evidence already determines the answer. If either of two criteria suffices, one positive observation establishes the endpoint even if the other is unknown. If both criteria are required, one negative observation rules it out. The logical operator determines how much evidence is needed.

**Table S15. Event evidence, entry into follow-up and the end of observation**

| Decision | Evidence or rule | Interpretation |
| --- | --- | --- |
| Any component suffices | Positive if any applicable component is positive. Negative if all are known negative. | Otherwise the composite is unknown. One negative and one unknown leave an unresolved possibility. |
| All components required | Negative if any required component is negative. Positive if all are known positive. | Otherwise the composite is unknown. Verify that the component dates meet any joint timing requirement. |
| Baseline eligibility | Separate a prior positive, a documented negative and an indeterminate baseline. | An analysis requiring a confirmed negative baseline has a different risk set from one excluding only documented positives. |
| Delayed entry | An assessment, specimen or qualifying event occurs after baseline. | Establish eligibility and prior event status at entry. If time is measured from an earlier origin, exclude pre-entry time from the risk set. |
| First or confirmed record | Retain the last known negative, first positive and any confirmation date. | State whether the target is first documentation, repeat confirmation, status at a visit or ever documented. Later recovery can change current status while leaving the first record intact. |
| Multiple domains | Record ties and the assessment intervals for each domain. | A shared detection date supplies no within-visit order. Overlapping intervals can also leave the order uncertain. |
| End of observation | Retain the last evaluable status, administrative end, withdrawal and death where recorded. | Specify which event ends observation and how competing events enter the analysis. A missed visit supplies no negative evidence. |

**Basis.** We studied the first annual treatment record after a negative baseline indicator. Composite rules, delayed entry and repeat confirmation illustrate other endpoints and designs.

**Example of a threshold rule.** Suppose two low scores among six establish a positive classification. Two observed low scores suffice for a positive result. With one low score, four above their cutoffs and one unknown, the classification is unresolved. If none is low and one is unknown, the rule is negative. This reasoning applies to a reconstructed rule when the available scores are otherwise valid. A supplied classification retains the definition used by its source.

A positive record after a negative visit identifies a change in observed status. For a reversible endpoint, an earlier episode may have occurred and resolved between visits. Treating that interval as a bound on the first biological onset requires additional assumptions.

#### Linking specimens, genetic records and imaging to clinical data

A participant and a visit code may identify several specimens, assays or images. Preserve the source identifier needed to distinguish them before reducing the data to one observation. Table S16 gives examples of how these records can enter a clinical table. The four analyses in this study did not evaluate assays, genotype effects or imaging methods.

**Table S16. Linkage and version checks for additional sources of clinical information**

| Source | Fields to retain | Decision before merging |
| --- | --- | --- |
| Blood or cerebrospinal fluid | Specimen identifier, matrix, draw date, assay project, platform, analyte, unit and replicate. | Confirm an eligible collection and the expected matrix. Resolve repeat runs within the assay before choosing among draws. Verify unit conversion and any transformation. |
| Detection limits | Reported value, qualifier, platform-specific limit and its unit. | Preserve an inequality or flag separately from a measured zero or a missing specimen. Document how flagged results enter the analysis. |
| Seed amplification assay | Collection and report dates, assay version, quality status and result. | A puncture documents collection. Require a linked result for classification. Keep failed or inconclusive assays distinct from a negative result. |
| Genetic information | Genotyping source, variant definition, call status and coding of allele count or carrier group. | Distinguish an untested person from a noncarrier. Define how multiple variants or carriers of variants in two genes contribute to groups. |
| Dopamine transporter imaging | Acquisition date, tracer, processing version, reference region, hemisphere and regional binding measure. | Resolve repeat acquisitions and quality exclusions. Define the side or bilateral summary before linking to a clinical outcome. |
| Magnetic resonance imaging | Scan or session identifier, acquisition date, processing version and quality status. | Specify which session anchors each clinical window. Keep a separate link for each repeat scan and apply the deadline for that scan. |
| Successive releases | Release identifier, retrieval date, dictionary, record key, measurement date and administrative cutoff. | Distinguish new participants, additional follow-up, amended values and definition changes. Reconstruct each historical sample from its own release. |

**Basis.** The two field definitions below come from the dictionary in Table S1. The linkage and historical release strategies are options for other studies. We used one curated release and later form exports.

**Dictionary examples.** In Project 276, `Lilly_ptau217p_LLOD` flags plasma p-tau217 results at or below the assay's detection limit of 0.056 pg/mL (row 116 of the 20260810 data dictionary). Row 91 defines `APOE_e4` as the number of copies of the allele (0, 1 or 2). Combining 1 and 2 produces a carrier indicator and changes the contrast.

A specimen drawn before baseline may have been analysed years later. Such a result can characterise a stored baseline sample retrospectively. To claim availability for prediction at baseline, document when the result could be accessed. A later export alone cannot establish that date.
